# Automating Gastric Cancer Registry Construction Using a Structured Large Language Model Pipeline: A Study of Korean–English Code-Mixed Pathology Reports

**DOI:** 10.64898/2026.12.03.26369629

**Authors:** Hungi Jung, So Hyun Kang, Myeongju Kim, Soon Jae Kwon, Mira Yoo, Dongjae Jeon, Young Suk Park, Tae-han Kim, Yun-suhk Suh

## Abstract

**Background:** Manual abstraction of code-mixed Korean–English pathology reports creates substantial workload and potential coding inconsistency. Structured extraction should account for report-section hierarchy and multi-label registry fields.

**Methods:** We developed a pipeline incorporating deterministic Micro-first processing and a dedicated Group runner. Development involved 100 patients, 39 registry fields, and three LLMs. EXAONE was subsequently evaluated in a patient-disjoint, 500-patient internal test using four configurations. Fixed predictions from both cohorts were re-evaluated before and after reference correction using one field-specific scoring policy. Patient-level bootstrap confidence intervals used 10,000 resamples; test-cohort paired comparisons included Holm correction across 15 tests.

**Results:** After reference correction, EXAONE E1 achieved 93.10% accuracy (95% CI, 91.72–94.36%) and 91.40% Macro F1 (89.70–93.11%) in development. In the internal test, E1 achieved 92.44% accuracy (95% CI, 91.71–93.16%), 90.04% Macro F1 (89.13–90.95%), and 82.38% Group F1 (80.17–84.46%). Pooled MAE was 0.114 cm (0.054–0.186). E1 outperformed the Micro-first ablation on accuracy, Macro F1, Group F1, and MAE and the Group-runner ablation on accuracy and Group F1 (all Holm-adjusted p = 0.0015). Test review corrected 76 registry cells across 35 patients; these were detected corrections rather than an estimate of overall registry error prevalence.

**Conclusion:** The internal test supports structured, section-aware extraction and dedicated multi-label processing. External and prospective validation remains necessary before routine registry deployment.

## 1. Introduction

Gastric cancer caused an estimated 968,000 new cases and 660,000 deaths worldwide in 2022, with a substantial East Asian burden [1]. Cancer registries support surveillance and real-world evidence, but manual abstraction from unstructured electronic medical records (EMRs) creates workload and coding errors [2–4]. Korean pathology reports intermix English terminology and Korean narrative, challenging extraction methods developed for monolingual text [5,6].

Large language models (LLMs) have shown promise for clinical information extraction [7–13], yet registry abstraction requires more than identifying isolated values. Pathology reports distinguish gross from microscopic findings, whose diagnostic priority affects value selection. Multi-label fields require several applicable categories to be extracted together [11,12,14]. Prompt design also influences clinical NLP performance [15,16].

We developed a structured pipeline combining Micro-first section prioritization and a dedicated multi-label Group runner. We compared three LLMs across 39 gastric cancer registry fields, examined component ablations and registry discrepancies in 100 development patients, and evaluated EXAONE in a patient-disjoint 500-patient internal test.

## 2. Methods

### 2.1. Study Design and Setting

This retrospective study received Seoul National University Bundang Hospital IRB approval (B-2312-873-102; approved on November 28, 2023) and followed the Declaration of Helsinki; informed consent was waived. The 500-patient test used an institution-local GPU server, retaining original patient identifiers and surgery dates for episode linkage and local review. Reporting followed the TRIPOD-LLM guideline [17].

The 100-patient cohort supported pipeline refinement and exploratory comparisons; a separate 500-patient cohort supported internal testing.

### 2.2. Study Population

The development sample comprised 100 randomly selected patients (seed 42) from 5,884 patients at a Korean tertiary academic hospital undergoing gastrectomy for gastric cancer during January 2016– November 2023 with available Cancer Registry records. Prospectively maintained registry records provided the reference.

For testing, all development patients and their episodes were excluded from eligible 2016–2023 registry records. We sampled 500 patients without replacement (seed 42), selecting one eligible episode per patient (episode-selection seed 42). Selection was fixed before inference and shared across configurations. This same-institution, same-period cohort provided patient-disjoint internal, not external or temporal, validation.

### 2.3. Data Sources

Episode-aligned EMR bundles included clinical notes, nursing records, operative and pathology reports, imaging interpretations, and laboratory results. Evaluation covered pathologic findings (Domain C), with pathology reports as the primary extraction source.

Test bundles were generated once and reused across E0, E1, A1, and A2, preserving source material while configuration-specific processing differed.

### 2.4. Target Fields

The 39 fields followed Korean gastric cancer pathology reporting standards [18]: 19 single-value fields and 20 binary members of three multi-label groups (EGC classification, circular location, and tubular location). Targets covered WHO/AGC/EGC/Lauren/Ming classification, invasion, tumor location and size, margins, TNM staging, and lymph node counts/locations (Supplementary Table S4).

### 2.5. Pipeline Architecture

Single-value processing comprised LLM Evidence Extraction from episode documents followed by Final Aggregation into the predefined registry format. The Group runner jointly predicted applicable labels as multi-hot sets. For section-dependent fields, Micro-first processing prioritized microscopic over gross findings, reflecting the final diagnostic assessment (Figure 1). This evaluated pathology module formed part of a broader registry-automation framework. Supplementary Appendix A details prompts, routing, normalization, and stopping rules.

**Figure 1.**
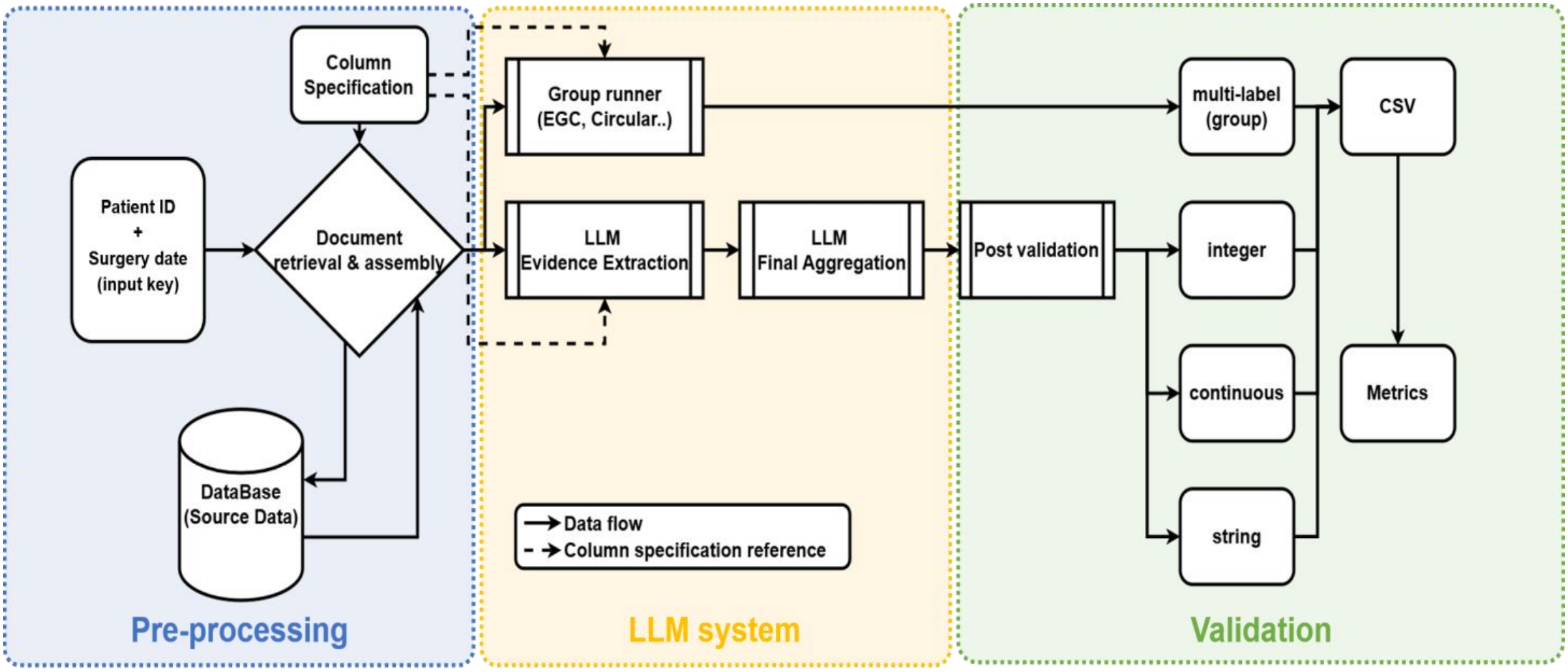
Overall workflow of the LLM-based extraction pipeline

### 2.6. Experimental Settings

E0 used reduced prompting with the full pipeline; E1 used engineered prompting. A1 disabled deterministic Micro-first processing while retaining prompt-level MICRO instructions and joint group routing; A2 removed the Group runner (Table 1). A1 disabled numeric section reordering and group MICRO prioritization, slicing/fallback, and evidence weighting. Development compared EXAONE-32B-AWQ [19] on an NVIDIA H100 GPU with MedGemma-27B-Text-FP8-Dynamic [20] and Qwen3-32B-FP8-Dynamic [21] on an NVIDIA RTX 3090 GPU. Prompts and rules were refined using recurring development discrepancies, targeting report structure and output formatting rather than patient-specific cases.

**Table 1.** Overview of experimental settings and ablation configurations.

| **Setting** | **Prompt** | **Micro-first processing** | **Group runner** |
|---|---|---|---|
| E0 (full pipeline + reduced prompt) | Reduced | On | On |
| E1 (full pipeline + engineered prompt) | Engineered | On | On |
| A1 (Deterministic Micro-first off) | Engineered | Off | On |
| A2 (Group runner off) | Engineered | On | Off |

The internal test evaluated EXAONE alone under all four configurations on one RTX 5090 (32 GB), using vLLM 0.14.0 and identical patients and document bundles.

### 2.7. AI-assisted code development

Claude (Anthropic) and Codex (OpenAI) assisted pipeline and evaluation-code development. Authors reviewed, tested, and modified generated code before use.

### 2.8. Outcome Measures

Both cohorts used one finalized field-specific evaluator. Cell accuracy counted exact normalized matches among evaluable cells, including confirmed absence matches. Numeric spelling and accession-number whitespace were normalized; other identifier characters were preserved. Point-valued exact matches had no tolerance. Group-member blanks meant unselected labels; legacy M-stage reference blanks meant zero.

Other reviewed reference absences matched valid empty predictions. Omitted known values, including zero, were incorrect unless the specification equated blank and zero. Failed/invalid predictions were not valid absence.

Macro F1 averaged extraction F1 across 19 single-value fields using reference-present observations, including zero. Correct values contributed true positives (TP); incorrect valid nonempty values contributed false positives (FP) and false negatives (FN); omitted, invalid, or failed predictions contributed FN. Reference absence remained in accuracy but not this F1. For each group, patient-level set F1 was 2TP/(2TP + FP + FN): valid empty/empty sets scored 1, one-sided empty sets scored 0, and invalid or failed group outputs scored 0. Group F1 equally averaged the three group-specific patient means.

Mean absolute error (MAE) pooled valid point-valued pairs for size and proximal/distal margins in centimeters; root mean squared error (RMSE) was supplementary. Bounded references retained inequalities for extraction scoring but were excluded from point errors, as were missing/invalid pairs. Error metrics therefore require interpretation alongside accuracy. Development predictions and original token/time summaries were retained without rerunning inference; cohorts were not pooled.

Test input/output/total tokens and recorded LLM-call times were summed per patient and summarized as mean ± sample standard deviation (SD). Exact group token records were counted once, avoiding rounding loss from allocation across member fields. Time included request/response waiting and aggregation-wrapper overhead, excluding document creation, startup, downtime, and unrecorded failed/interrupted calls; it was not end-to-end workflow time.

### 2.9. Ground-Truth Quality Review

Development agreement checks covered 3,900 cells. All 565 historical EXAONE E1 discordances were reviewed against source documents by the first author, with suspected registry errors subsequently confirmed by the supervising clinician. Review distinguished prediction errors, registry errors, and errors in both.

Test review examined E1–registry discrepancies and reference ambiguities against source documents and field specifications. Versioned corrections were applied identically to all configurations. Fixed predictions were scored before and after correction; this was not independent reannotation of every cell.

### 2.10. Statistical Analysis

Pointwise 95% percentile intervals used 10,000 patient-bootstrap resamples (seed 42), keeping all 39 fields together. Each patient contributed one episode. All eight development settings were re-evaluated against both references; before–after changes were descriptive, not significance tests. Full definitions and supplementary RMSE results appear in Appendix A and Tables S3/S5.

Test contrasts compared E1 with E0, A1, and A2 using the same patients in each bootstrap draw and approximate two-sided centered-bootstrap tests [22]. Holm adjustment covered 15 contrasts across accuracy, Macro F1, Group F1, MAE, and RMSE [23] (Supplementary Table S6). Contrasts were E1 minus the comparator. Procedures were finalized after inspecting estimates. Inference was conditional on fixed predictions and the corrected reference; paired p values apply only to the test cohort.

## 3. Results

### 3.1. Cohort Characteristics

Development patients had mean age 64.5 ± 11.8 years; 71% were male and 67% had stage I disease. Mean tumor size was 3.33 ± 2.56 cm (Table 2; Supplementary Table S2).

**Table 2.** Demographic and pathologic characteristics of the 100-patient development cohort. Staged per AJCC 8th edition (2017) [24].

| **Characteristic** | **Value (n = 100)** |
|---|---|
| **Demographics** |  |
| Age (years), mean ± SD | 64.5 ± 11.8 |
| Age (years), median [IQR] | 65 [58–72] |
| Sex, male | 71 (71.0%) |
| Sex, female | 29 (29.0%) |
| **Tumor characteristics** |  |
| Tumor size (cm), mean ± SD * | 3.33 ± 2.56 (n=92) |
| Tumor location, most common (Tubular) † | Lower third: 54 (54.0%) |
| No. of lesions, multiple (≥2) | 4 (4.0%) |
| **Histology (Lauren classification)** |  |
| Intestinal | 51 (51.0%) |
| Diffuse | 36 (36.0%) |
| Mixed | 2 (2.0%) |
| Not classified / missing | 11 (11.0%) |
| **Invasion, present** |  |
| Lymphatic invasion | 29 (29.0%) |
| Vascular invasion | 10 (10.0%) |
| Perineural invasion | 21 (21.0%) |
| **Pathologic stage (AJCC 8th)** |  |
| Stage I | 67 (67.0%) |
| — IA | 56 (56.0%) |
| — IB | 11 (11.0%) |
| Stage II | 6 (6.0%) |
| — IIA | 3 (3.0%) |
| — IIB | 3 (3.0%) |
| Stage III | 14 (14.0%) |
| — IIIA | 5 (5.0%) |
| — IIIB | 6 (6.0%) |
| — IIIC | 3 (3.0%) |
| Stage IV | 7 (7.0%) |
| Stage 0 (Tis) / missing | 6 (6.0%) |
| **Resection margins (cm), mean ± SD** \* |  |
| Proximal margin * | 3.66 ± 2.73 (n=94) |
| Distal margin * | 5.19 ± 5.95 (n=94) |
| **Lymph node dissection** \* |  |
| No. of retrieved LNs, mean ± SD * | 52.6 ± 18.2 (n=93) |
| No. of positive LNs, mean ± SD * | 2.6 ± 6.1 (n=93) |

**\* Fields with n < 100 exclude cases where the value was missing or unparseable from the free-text source field. † Tubular location is a multi-label field, so subcategory percentages may sum to more than 100%. Detailed T/N/M category, WHO differentiation, and Borrmann gross-type breakdowns are provided in Supplementary Table S2. Cohort characteristics are retained from the original descriptive summary and were not recalculated after reference correction; corrected-reference performance is reported separately in Tables 3 and 4.**

### 3.2. Model Comparison

Under E0, Qwen3 had the highest observed development accuracy (83.69%) and Macro F1 (77.63%); MedGemma had the highest Group F1 (77.17%). Under E1, EXAONE led these metrics: 93.10% (95% CI, 91.72–94.36%), 91.40% (89.70–93.11%), and 85.53% (81.67–89.04%), respectively (Table 3; Figure 2). Comparisons were descriptive. Qwen3 E1’s zero MAE and [0, 0] bootstrap interval applied only to scorable numeric pairs, not perfect overall extraction or zero population error. Supplementary Table S3 reports all eight settings before/after correction with intervals.

**Table 3.** Development-cohort performance after reference correction under the unified scoring policy (n = 100).

| **Model** | **Setting** | **Accuracy (%)** | **Macro F1 (%)** | **Group F1 (%)** | **MAE (cm)** | **Tokens / patient** |
|---|---|---|---|---|---|---|
| MedGemma-27B | E0 | 77.74 | 63.88 | 77.17 | 0.1294 | 88.1K |
| Qwen3-32B | E0 | 83.69 | 77.63 | 59.56 | 0.0904 | 109.8K |
| EXAONE-32B | E0 | 73.51 | 51.69 | 75.17 | 0.3012 | 80.0K |
| MedGemma-27B | E1 | 85.10 | 83.17 | 74.00 | 0.1018 | 110.6K |
| Qwen3-32B | E1 | 88.08 | 85.75 | 67.33 | 0.0000 | 132.7K |
| EXAONE-32B | E1 | 93.10 | 91.40 | 85.53 | 0.0096 | 111.0K |

**Figure 2.**
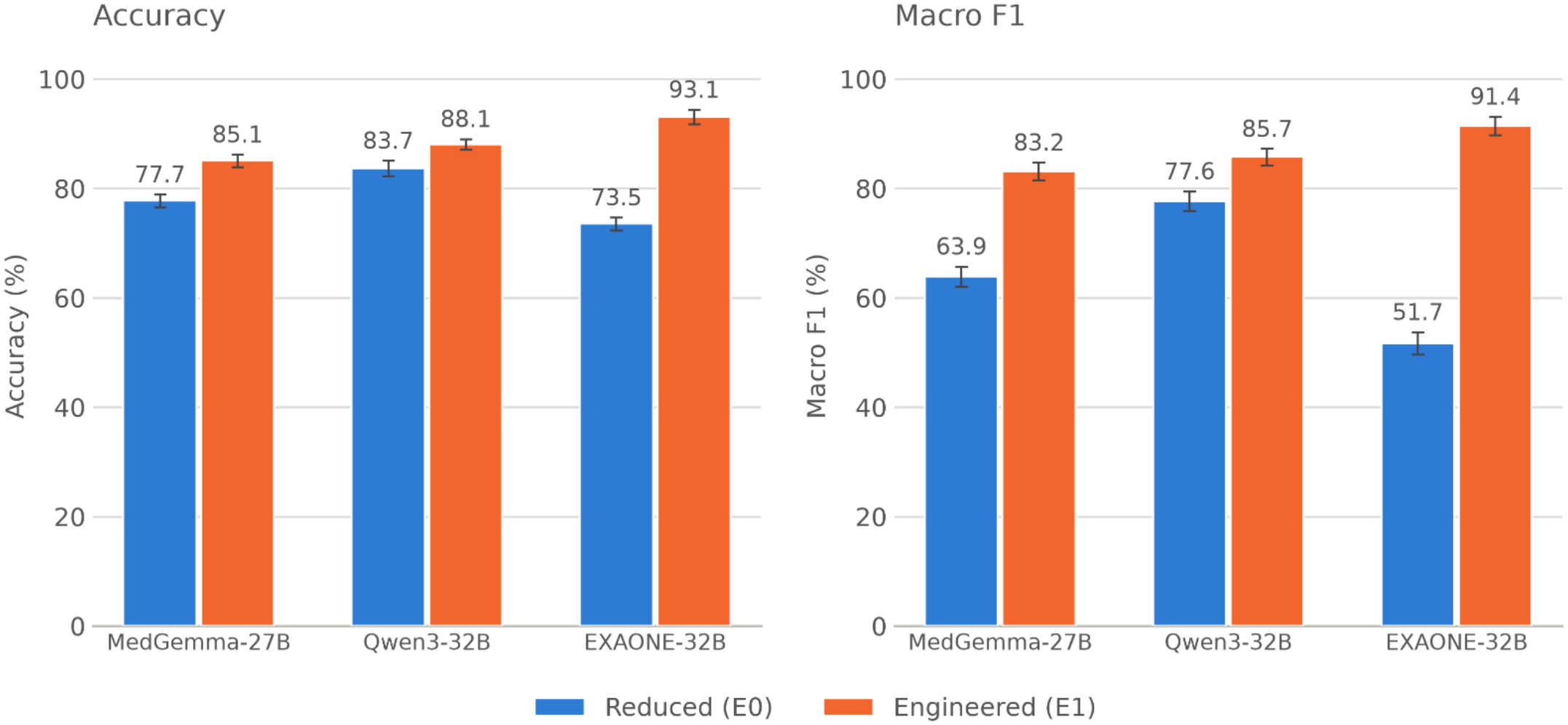
Development model performance after reference correction. Error bars show patient-bootstrap 95% confidence intervals.

### 3.3. Ablation

Development A1 reduced accuracy from 93.10% to 84.82%, Macro F1 from 91.40% to 78.55%, and Group F1 from 85.53% to 66.71%; MAE increased from 0.0096 to 2.2229 cm. A2 yielded 78.00% accuracy and 48.76% Group F1, with 91.46% Macro F1 and unchanged MAE (Table 4; Figure 3). Comparisons were descriptive; resource values came from original runs.

**Table 4.** EXAONE development-cohort ablations after reference correction (n = 100).

| **Setting** | **Accuracy (%)** | **Macro F1 (%)** | **Group F1 (%)** | **MAE (cm)** | **Time (s/patient)** | **Tokens / patient** |
|---|---|---|---|---|---|---|
| E0 | 73.51 | 51.69 | 75.17 | 0.3012 | 453.34 | 80.0K |
| E1 | 93.10 | 91.40 | 85.53 | 0.0096 | 270.14 | 111.0K |
| A1 | 84.82 | 78.55 | 66.71 | 2.2229 | 294.33 | 120.9K |
| A2 | 78.00 | 91.46 | 48.76 | 0.0096 | 470.14 | 267.7K |

Disabling deterministic Micro-first processing (A1) reduced overall, single-value, and multi-label performance; removing the Group runner (A2) most strongly affected multi-label extraction.

**Figure 3.**
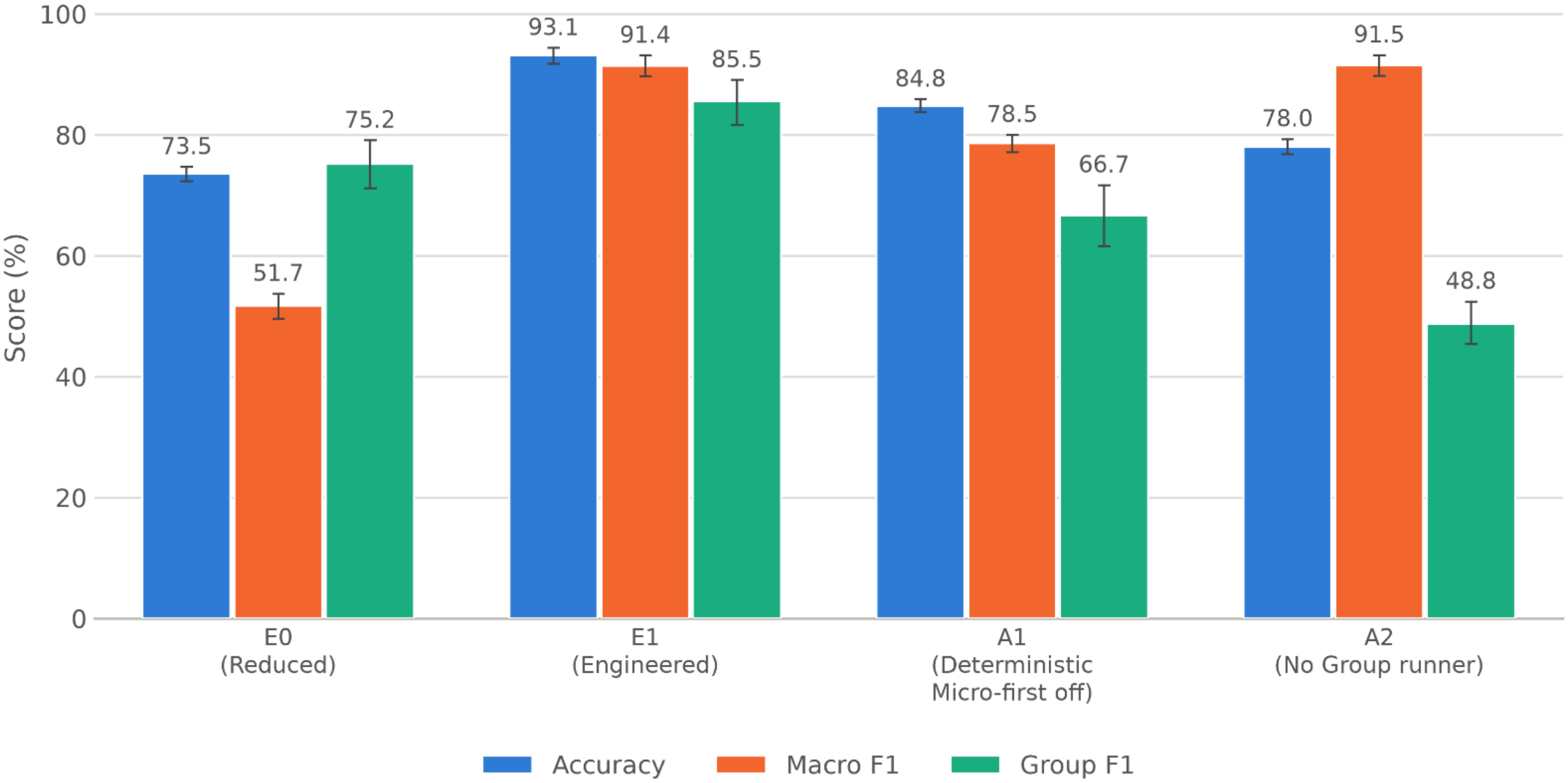
EXAONE development ablations after reference correction. Error bars show patient-bootstrap 95% confidence intervals.

### 3.4. Ground-Truth Quality in the Development Cohort

Review confirmed 29 registry errors among 565 discordant cells (5.13%), representing 0.74% of 3,900 cells; 28 favored the LLM prediction. This detected proportion was not overall error prevalence. With predictions unchanged, EXAONE E1 accuracy rose from 92.41% to 93.10%, Macro F1 from 90.84% to 91.40%, and Group F1 from 84.87% to 85.53%; MAE fell from 0.1084 to 0.0096 cm. Not every metric improved: A2 Group F1 decreased and MedGemma E0 MAE increased (Supplementary Table S3).

### 3.5. Per-Field and Group Performance

Corrected EXAONE E1 F1 varied across 19 single fields and three groups (Supplementary Table S1; Figure S1). Their descriptive 22-entry mean was 90.6% (median 96.9%); nine scored 100%. Positive-node location (54.8%), M stage (56.1%), and EGC set F1 (72.3%) were lowest; accession-number F1 was 93.8%. This summary is distinct from Macro F1 and Group F1.

### 3.6. Internal Held-Out Test Cohort

The fixed test sample contained 500 unique patients and one episode per patient, without development overlap. All configurations completed inference for 500 episodes and 19,500 target cells. Nineteen patients had multiple eligible episodes before selection. Patients, rather than cells, were the resampling unit.

Corrected E1 accuracy was 92.44% (95% CI, 91.71–93.16%), Macro F1 90.04% (89.13–90.95%), Group F1 82.38% (80.17–84.46%), and MAE 0.114 cm (0.054–0.186) (Table 5; Supplementary Figure S2). Supplementary Table S5 includes RMSE.

**Table 5.** EXAONE performance after reference correction in the 500-patient internal test cohort.

| **Setting** | **Accuracy (%)** | **Macro F1 (%)** | **Group F1 (%)** | **MAE (cm)** |
|---|---|---|---|---|
| E0 | 79.22<br>(78.53–79.90) | 61.49<br>(60.60–62.37) | 81.14<br>(79.09–83.17) | 0.496<br>(0.296–0.830) |
| E1 | 92.44<br>(91.71–93.16) | 90.04<br>(89.13–90.95) | 82.38<br>(80.17–84.46) | 0.114<br>(0.054–0.186) |
| A1 | 84.65<br>(84.01–85.27) | 77.32<br>(76.49–78.19) | 66.74<br>(64.40–69.08) | 2.445<br>(2.250–2.640) |
| A2 | 78.67<br>(78.04–79.29) | 90.02<br>(89.11–90.94) | 48.93<br>(47.31–50.58) | 0.114<br>(0.054–0.186) |

Values are point estimates with 95% patient-level percentile bootstrap confidence intervals in parentheses (10,000 resamples). Accuracy, Macro F1, and Group F1 are expressed as percentages. Macro F1 refers to the GT-present single-value-field macro average. Group F1 is the equal mean of the three patient-level set-F1 group means; valid empty–empty sets contribute 1. MAE pools valid point-valued pairs from tumor size and proximal/distal margins. Each configuration used the same 500 patients and 39 target fields; numerical-error denominators depend on valid numeric pairs. E0, reduced prompting; E1, engineered prompting with both components; A1, deterministic Micro-first processing disabled; A2, Group runner removed. RMSE is reported in Supplementary Table S5.

All reported p values were Holm-adjusted. E1 outperformed E0 in accuracy and Macro F1 (p = 0.0015 each), but not Group F1 (p = 0.3704) or MAE (p = 0.0960). E1 outperformed A1 on all four main metrics (p = 0.0015 each). Against A2, accuracy and Group F1 improved (p = 0.0015 each); Macro F1 did not differ significantly (p = 1.0000), and MAE was identical. Supplementary Table S6 retains all 15 tests, including RMSE.

Mean total tokens per patient were 112,181.7 ± 23,031.0 (E1), 84,666.9 ± 14,601.0 (E0), 122,177.8 ± 20,242.0 (A1), and 272,245.1 ± 43,807.6 (A2). Corresponding cumulative LLM-call times were 294.58 ± 56.83, 267.31 ± 48.61, 313.45 ± 49.67, and 511.60 ± 72.99 s (mean ± SD; Supplementary Table S7).

### 3.7. Ground-Truth Quality Review in the Test Cohort

Test review changed 76 cells across 35 patients: 64 registry-only errors and 12 errors shared with E1. These detected corrections comprised 0.39% of target cells, not overall error prevalence. Accuracy rose from 92.13% to 92.44% (E1), 79.08% to 79.22% (E0), 84.43% to 84.65% (A1), and 78.42% to 78.67% (A2). E1/A2 MAE fell from 0.119 to 0.114 cm; E0 MAE increased slightly from 0.4961 to 0.4963 cm. Predictions remained unchanged.

## 4. Discussion

The internal test supports complementary contributions of section prioritization and joint multi-label extraction for code-mixed registry documents. It also suggests a role for discrepancy-driven quality assurance.

Engineered prompting improved accuracy and Macro F1 across development models [15,16], but Group F1 declined slightly for MedGemma. EXAONE’s descriptive advantage cannot be attributed to Korean pretraining alone because architecture, quantization, and execution differed.

Test ablations supported deterministic Micro-first processing across the main endpoints and the Group runner for accuracy and Group F1. Nonsignificant differences do not establish equivalence.

Registry audits document annotation imperfections [4]. Truhn et al. proposed LLM consistency checking [7], while Dai et al. integrated predicted codes into a registrar-facing interface [25]. Our detected corrections support investigating source-linked discrepancy flags for expert review.

Because review was discrepancy-triggered, these findings do not establish human abstraction accuracy or a direct human-versus-LLM comparison.

### 4.1. Clinical Translation Roadmap

The present study establishes retrospective internal validation, not clinical deployment. We propose a staged pathway for assisted registry abstraction by trained registrars and clinical reviewers. First, the frozen pipeline would undergo temporal and external validation using independently adjudicated reference data, including concordant as well as discordant cells. Evaluation should examine stage, report format, and rare-field subgroups, with acceptance criteria agreed before testing.

Second, a prospective silent evaluation within institutional infrastructure would assess episode linkage, missing or failed outputs, registry-code compatibility, and processing reliability without changing clinical records. Third, an assisted-workflow pilot could display candidate values alongside source evidence for registrar confirmation; registry updates would require human approval. Comparison with usual abstraction should measure active review time, correction burden, field completeness, and adjudicated coding errors, rather than infer workload savings from LLM-call duration.

Access controls, versioned outputs, and an audit trail would support investigation of errors. Routine use would require acceptable performance and workload results, staff training, monitoring for report-template or model changes, and a route to suspend the system when failures occur. These steps are proposed future evaluations; patient benefit, workload reduction, and routine adoption have not been established.

### 4.2. Comparison with Prior Work

Prior pathology extraction studies often lacked explicit section priority or joint multi-label handling [7,8,11,12]. Our results extend code-mixed clinical extraction work [13]. Chow et al. evaluated broader English-language cancer abstraction [26], whereas Aal Abdulsalam et al. found inconsistent gains from section-based processing [27]. Task-specific diagnostic hierarchy and label dependencies may matter more than decomposition alone.

### 4.3. Field-level performance patterns as a design consideration

Staging, positive-node location, and EGC remained difficult, suggesting dependence on source-information availability and organization. High reference-present F1 does not establish correct handling of undocumented values.

### 4.4. Limitations

Development estimates may be optimistic because the same 100 patients supported refinement and evaluation; 67% had stage I disease. The internal test shares institution and calendar period, so external/temporal validity remains untested, and precision for rare categories depends on positive-case counts rather than total sample size. Only pathology fields were evaluated, without measured workload or clinical benefit. AWQ/H100 versus FP8/RTX 3090 limits attribution of development differences to model identity alone; the RTX 5090 test environment also prevents causal interpretation of cross-cohort runtime differences.

Discrepancy-focused review can miss errors shared by predictions and registry annotations. The development 0.74% detected error proportion is a lower bound, conditional on correct adjudication. Test review centered on E1; applying corrections uniformly does not remove selection bias. Neither cohort underwent complete independent reannotation or inter-rater reliability assessment. Bootstrap intervals describe patient-sampling uncertainty conditional on fixed predictions and references; they omit adjudication and repeated-generation uncertainty. Scoring/statistical procedures were finalized after examining results. Numeric-error denominators vary with valid pairs, limiting comparisons based on MAE alone. Cohort composition and execution differences also limit causal interpretation of cross-cohort performance.

Further work should evaluate additional registry domains and the prospective, temporal, and external validation steps outlined above.

## 5. Conclusion

A structured LLM pipeline achieved 92.44% accuracy (95% CI, 91.71–93.16%) after reference correction in a 500-patient internal test. Paired analyses supported Micro-first processing and multi-label handling. Registry discrepancy detection warrants further study; prospective workflow and external validation are needed before routine use.

## Summary Table

### What was already known on the topic

- LLMs can extract structured information from unstructured clinical and pathology reports.
- Prompt engineering can substantially influence LLM performance in clinical NLP tasks.
- Existing approaches rarely address section hierarchy and multi-label registry fields together.

### What this study added to our knowledge

- A patient-disjoint 500-patient internal test achieved 92.44% accuracy after reference correction (95% CI, 91.71–93.16%).
- Paired analyses supported complementary contributions of Micro-first processing and dedicated set-based multi-label extraction.
- Source-document discrepancy review identified 76 registry-cell corrections across 35 test patients, supporting further study of LLM-assisted registry auditing.

## CRediT Author Statement

**Hungi Jung:** Conceptualization, Methodology, Software, Validation, Formal analysis, Investigation, Data curation, Visualization, Project administration, Writing – original draft, Writing – review & editing.

**So Hyun Kang:** Conceptualization, Methodology, Validation, Supervision, Project administration, Writing – review & editing.

**Myeongju Kim:** Project administration, Writing – review & editing.

**Soon Jae Kwon:** Validation, Writing – review & editing.

**Mira Yoo:** Validation, Writing – review & editing.

**Dongjae Jeon:** Validation, Writing – review & editing.

**Young Suk Park:** Validation, Writing – review & editing.

**Tae-han Kim:** Validation, Writing – review & editing.

**Yun-suhk Suh:** Validation, Writing – review & editing.

## Ethics Approval

This retrospective study was approved by the Institutional Review Board of Seoul National University Bundang Hospital (IRB No. B-2312-873-102, approved on November 28, 2023) and performed in accordance with the Declaration of Helsinki. The requirement for informed consent was waived. Data handling for the internal test is described in Section 2.1 and Supplementary Appendix A.

## Data Availability

The patient-level clinical data used in this study are not publicly available because of patient privacy and institutional data-governance requirements. Access to the data is subject to approval by Seoul National University Bundang Hospital and applicable institutional and ethical requirements.

## Declaration of Generative AI and AI-assisted Technologies in the Manuscript Preparation Process

During the preparation of this work, the authors used Claude (Anthropic) and ChatGPT (OpenAI) to assist with literature synthesis, manuscript organization, and language editing. After using these tools, the authors reviewed, verified, and edited the content as needed and take full responsibility for the content of the published article.

## Acknowledgements

We thank the Center for Artificial Intelligence in Healthcare of Seoul National University Bundang Hospital (SNUBH) for technical and infrastructure support.

