## Supplementary Materials: Tables S1-S7, Figures S1-S2, and Appendix A for "Automating Gastric Cancer Registry Construction Using a Structured Large Language Model Pipeline: A Study of Korean–English Code-Mixed Pathology Reports"

Supplementary Table S1 and Figure S1 report EXAONE E1 performance after reference correction in the 100-patient development cohort. The same field-specific evaluator was used for the 500-patient internal test. Main Tables 3–4 summarize development-cohort comparisons. Supplementary Table S3 provides all development estimates and confidence intervals before and after reference correction, and Table S4 defines the evaluated registry fields. Main Table 5 presents the principal internal-test performance results; Supplementary Tables S5–S6 provide the full test-cohort metrics, including RMSE, and paired comparisons. Supplementary Table S7 reports recorded token usage and cumulative LLM-call time per patient in the test cohort.

Supplementary Figure S1 is supplied separately. It displays the same 22 entries and confidence intervals as Table S1.

**Supplementary Table S1. EXAONE E1 field and group F1 after reference correction in the development cohort (n = 100).**

| Field / group | Evaluation unit | Cohort n | F1 (%) | 95% CI (%) |
| --- | --- | --- | --- | --- |
| Circular locations | Patient set | 100 | 92.67 | 88.00–96.67 |
| EGC classifications | Patient set | 100 | 72.33 | 64.00–80.33 |
| Tubular locations | Patient set | 100 | 91.60 | 86.00–96.60 |
| Locations of positive LNs | Single field | 100 | 54.84 | 37.14–72.41 |
| M stage | Single field | 100 | 56.14 | 45.96–65.90 |
| T stage | Single field | 100 | 79.37 | 70.90–87.29 |
| N stage | Single field | 100 | 82.80 | 74.87–90.05 |
| TNM stage | Single field | 100 | 84.75 | 78.11–90.61 |
| WHO classification | Single field | 100 | 92.15 | 86.60–96.88 |
| No. of lesions | Single field | 100 | 94.95 | 90.45–98.49 |
| Pathology accession no. | Single field | 100 | 93.81 | 88.54–97.96 |
| Distal resection margin (cm) | Single field | 100 | 98.94 | 96.70–100.00 |
| Ming classification | Single field | 100 | 100.00 | 100.00–100.00 |
| Proximal resection margin (cm) | Single field | 100 | 100.00 | 100.00–100.00 |
| No. of positive LNs | Single field | 100 | 98.92 | 97.21–100.00 |
| Lymphatic invasion | Single field | 100 | 100.00 | 100.00–100.00 |
| Lauren classification | Single field | 100 | 100.00 | 100.00–100.00 |
| Tumor size (cm) | Single field | 100 | 100.00 | 100.00–100.00 |
| Perineural invasion | Single field | 100 | 100.00 | 100.00–100.00 |
| No. of retrieved LNs | Single field | 100 | 100.00 | 100.00–100.00 |
| Vascular invasion | Single field | 100 | 100.00 | 100.00–100.00 |
| AGC classification | Single field | 100 | 100.00 | 100.00–100.00 |

Single-field F1 is calculated over reference-present observations, including known zeros; cohort n is not the field-specific denominator. Patient-set F1 includes valid empty/empty sets as 1. Intervals are pointwise 95% percentile intervals from 10,000 patient-level bootstrap resamples (seed 42). The descriptive mean across these 22 entries is 90.6% (median, 96.9%; nine entries at 100%); this is distinct from single-field Macro F1 (91.40%) and Group F1 (85.53%). Degenerate intervals describe the observed resampling distribution and do not establish perfect population performance.

Supplementary Table S2. Previously reported development-cohort pathologic staging and histologic subtype summary (n = 100), corresponding to main Table 2.

| Characteristic | Value (n = 100) |
| --- | --- |
| **Depth of invasion (T category, AJCC 8th)** | |
| T1a | 29 (29.0%) |
| T1b | 36 (36.0%) |
| T2 | 5 (5.0%) |
| T3 | 9 (9.0%) |
| T4a | 8 (8.0%) |
| T4b | 3 (3.0%) |
| No residual tumor at resection (ypT0) | 4 (4.0%) |
| Not recorded | 6 (6.0%) |
| **Nodal status (N category, AJCC 8th)** | |
| N0 | 63 (63.0%) |
| N1 (1–2 nodes) | 12 (12.0%) |
| N2 (3–6 nodes) | 6 (6.0%) |
| N3a (7–15 nodes) | 7 (7.0%) |
| N3b (≥16 nodes) | 5 (5.0%) |
| Not recorded (Nx) | 7 (7.0%) |
| **Distant metastasis (M category)** | |
| M0 | 89 (89.0%) |
| M1 | 7 (7.0%) |
| Not recorded | 4 (4.0%) |
| **Differentiation (WHO classification, 5th ed.)** | |
| Papillary | 1 (1.0%) |
| Well differentiated tubular | 12 (12.0%) |
| Moderately differentiated tubular | 31 (31.0%) |
| Poorly differentiated tubular | 13 (13.0%) |
| Poorly cohesive carcinoma | 17 (17.0%) |
| Mixed carcinoma | 8 (8.0%) |
| Other | 9 (9.0%) |
| No residual tumor | 5 (5.0%) |
| Not recorded | 4 (4.0%) |
| **Gross type (Borrmann classification), advanced gastric cancer only** | |
| Type II | 2 (2.0%) |
| Type III | 20 (20.0%) |
| Type IV | 2 (2.0%) |
| Not applicable (EGC) / not recorded | 76 (76.0%) |

This descriptive cohort table retains the previously reported counts from the cohort summary; it was not recalculated from the performance reanalysis. It is separate from the corrected-reference performance estimates in Tables S1 and S3 and main Tables 3–4.

**Supplementary Table S3. Development-cohort performance before and after reference correction under the unified scoring policy (n = 100).**

| Model | Setting | Metric | Before (95% CI) | After (95% CI) | After − before |
|---|---|---|---|---|---|
| | | Accuracy (%) | 92.41 (90.77–93.90) | 93.10 (91.72–94.36) | +0.692 |
| | | Macro F1 (%) | 90.84 (89.12–92.56) | 91.40 (89.70–93.11) | +0.561 |
| EXAONE | E1 | Group F1 (%) | 84.87 (80.67–88.60) | 85.53 (81.67–89.04) | +0.667 |
| | | MAE (cm) | 0.1084 (0.0000–0.2759) | 0.0096 (0.0000–0.0297) | -0.0988 |
| | | RMSE (cm) | 1.2267 (0.0000–2.0702) | 0.1608 (0.0000–0.2830) | -1.0659 |
| | | Accuracy (%) | 73.49 (72.28–74.67) | 73.51 (72.31–74.67) | +0.026 |
| | | Macro F1 (%) | 51.72 (49.61–53.70) | 51.69 (49.58–53.71) | -0.034 |
| EXAONE | E0 | Group F1 (%) | 75.17 (70.94–79.22) | 75.17 (71.17–79.06) | 0.000 |
| | | MAE (cm) | 0.3771 (0.0687–0.8824) | 0.3012 (0.0480–0.7524) | -0.0759 |
| | | RMSE (cm) | 3.2641 (0.5529–5.4942) | 3.0137 (0.4032–5.2221) | -0.2503 |
| | | Accuracy (%) | 84.26 (83.00–85.44) | 84.82 (83.74–85.85) | +0.564 |
| | | Macro F1 (%) | 77.94 (76.45–79.44) | 78.55 (77.10–79.99) | +0.602 |
| EXAONE | A1 | Group F1 (%) | 66.04 (60.78–71.16) | 66.71 (61.56–71.64) | +0.667 |
| | | MAE (cm) | 2.3699 (1.9440–2.8294) | 2.2229 (1.8199–2.6572) | -0.1470 |
| | | RMSE (cm) | 4.8957 (4.1122–5.6510) | 4.6783 (3.9025–5.4307) | -0.2174 |
| | | Accuracy (%) | 77.36 (75.95–78.74) | 78.00 (76.74–79.26) | +0.641 |
| | | Macro F1 (%) | 90.90 (89.16–92.64) | 91.46 (89.75–93.17) | +0.561 |
| EXAONE | A2 | Group F1 (%) | 48.96 (45.67–52.49) | 48.76 (45.34–52.39) | -0.200 |
| | | MAE (cm) | 0.1084 (0.0000–0.2759) | 0.0096 (0.0000–0.0297) | -0.0988 |
| | | RMSE (cm) | 1.2267 (0.0000–2.0702) | 0.1608 (0.0000–0.2830) | -1.0659 |
| | | Accuracy (%) | 87.59 (86.33–88.69) | 88.08 (87.03–89.00) | +0.487 |
| | | Macro F1 (%) | 85.33 (83.71–86.78) | 85.75 (84.17–87.19) | +0.420 |
| Qwen3 | E1 | Group F1 (%) | 67.33 (62.67–72.00) | 67.33 (62.67–72.00) | 0.000 |
| | | MAE (cm) | 0.1007 (0.0000–0.2707) | 0.0000 (0.0000–0.0000) | -0.1007 |
| | | RMSE (cm) | 1.2293 (0.0000–2.0925) | 0.0000 (0.0000–0.0000) | -1.2293 |
| | | Accuracy (%) | 83.33 (81.82–84.77) | 83.69 (82.26–85.03) | +0.359 |
| | | Macro F1 (%) | 77.67 (75.92–79.42) | 77.63 (75.83–79.43) | -0.038 |
| Qwen3 | E0 | Group F1 (%) | 58.89 (54.44–63.22) | 59.56 (55.22–63.78) | +0.667 |
| | | MAE (cm) | 0.1336 (0.0132–0.3054) | 0.0904 (0.0230–0.1747) | -0.0432 |
| | | RMSE (cm) | 1.2499 (0.1986–2.0829) | 0.6231 (0.2533–0.9161) | -0.6268 |
| | | Accuracy (%) | 84.51 (83.10–85.74) | 85.10 (83.90–86.18) | +0.590 |
| | | Macro F1 (%) | 82.79 (81.13–84.27) | 83.17 (81.48–84.69) | +0.380 |
| MedGemma | E1 | Group F1 (%) | 73.33 (68.67–77.78) | 74.00 (69.44–78.33) | +0.667 |
| | | MAE (cm) | 0.1161 (0.0055–0.2847) | 0.1018 (0.0117–0.2363) | -0.0143 |
| | | RMSE (cm) | 1.2305 (0.0910–2.0720) | 0.9682 (0.1659–1.6228) | -0.2623 |
| | | Accuracy (%) | 77.31 (75.92–78.62) | 77.74 (76.51–78.87) | +0.436 |
| | | Macro F1 (%) | 63.80 (61.87–65.59) | 63.88 (61.97–65.67) | +0.077 |
| MedGemma | E0 | Group F1 (%) | 76.50 (71.56–81.22) | 77.17 (72.39–81.78) | +0.667 |
| | | MAE (cm) | 0.1208 (0.0109–0.2900) | 0.1294 (0.0192–0.3164) | +0.0086 |
| | | RMSE (cm) | 1.2336 (0.1286–2.0735) | 1.0462 (0.1758–1.7599) | -0.1874 |

Values are point estimates with pointwise patient-bootstrap 95% percentile confidence intervals (10,000 resamples). Accuracy and F1 are percentages; their differences are percentage points. MAE/RMSE and their differences are in cm. Differences use unrounded estimates and are descriptive; no confidence interval or p value for a before–after change is inferred from the two separate intervals. All settings use the same 100 patient–episodes and their fixed predictions. Numeric errors pool scorable point-valued pairs only. Qwen3 E1’s [0, 0] intervals describe an empirical zero-error bootstrap distribution, not certainty about population error.

**Supplementary Table S4. Definitions of the 39 evaluated Cancer Registry fields (pathologic findings domain).**

| Field | Definition | Format / Values |
|---|---|---|
| No. of lesions | Number of synchronous gastric cancer lesions | int; non-negative lesion count |
| Pathology number | Specimen accession number for surgical pathology | string |
| WHO classification | Histologic type per WHO 5th edition | int; registry codes 0–7, 98, 99 |
| AGC classification | Gross type for advanced gastric carcinoma | int; 1=Type I, 2=Type II, 3=Type III, 4=Type IV, 0=Type V |
| EGC classification (multi-label) | Gross type for early gastric carcinoma | multi-label; 1=Type I, 2=Type IIa, 3=Type IIb, 4=Type IIc, 5=Type III, 99=Unknown |
| Lauren classification | Histologic type per Lauren classification | int; 1=Intestinal, 2=Diffuse, 3=Mixed, 99=Indeterminate |
| Ming classification | Tumor border classification | int; 1=Infiltrative, 2=Expanding |
| Lymphatic invasion | Presence of lymphatic invasion | int; 0=Not identified, 1=Others |
| Vascular invasion | Presence of vascular (venous) invasion | int; 0=Not identified, 1=Others |
| Perineural invasion | Presence of perineural invasion | int; 0=Not identified, 1=Others |
| Circular location (multi-label) | Circumferential location(s) of tumor | multi-label; 6 categories (lesser/greater curvature, anterior/posterior wall, circular, unknown) |
| Tubular location (multi-label) | Longitudinal location(s) of tumor | multi-label; 8 categories (upper/middle/lower third, duodenum, esophagus, jejunum, remnant stomach, small intestine) |
| Size (cm) | Tumor size | continuous |
| Margin (proximal) | Proximal resection margin | continuous |
| Margin (distal) | Distal resection margin | continuous |
| T stage | Pathologic T stage | int; 0=Tis, 1=T1a, 2=T1b, 3=T2, 4=T3, 5=T4a, 6=T4b |
| N stage | Pathologic N stage | int; 0=N0, 1=N1, 2=N2, 3=N3a, 4=N3b |
| M stage | Pathologic M stage | int; 0=M0, 1=M1 |
| TNM stage | Composite pathologic stage | int; registry-defined TNM grouping (codes 1–8, 98, 99) |
| No. of retrieved LNs | Total number of lymph nodes retrieved | int; non-negative count |
| No. of positive LNs | Number of metastatic lymph nodes | int; non-negative count |
| Locations of positive LNs | Anatomic location(s) of metastatic lymph nodes | string (free text) |

Note: The 22 entries comprise 19 single-value fields and three multi-label groups. The groups are represented by 20 binary member columns (EGC classification, 6; circular location, 6; tubular location, 8), yielding 39 evaluated columns in total (19 + 20). Each multi-label group is displayed as one entry in this table.

The formats above describe the registry specification; group-category labels identify binary member columns, with blank or 0 denoting an unselected label. T-stage code 98 was additionally accepted in the finalized evaluation following researcher confirmation; it was not present in the original spreadsheet code list, and no clinical meaning was assigned to it. Recorded proximal-margin bounds such as $<0.5$ cm retained their relation for exact extraction scoring and were excluded from point-valued MAE/RMSE calculations. Other blank-value conventions and normalization rules are detailed in Supplementary Appendix A, Section A7.

**Supplementary Table S5. Full EXAONE performance after reference correction in the 500-patient internal test cohort.**

| Setting | Accuracy (%) | Macro F1 (%) | Group F1 (%) | MAE (cm) | RMSE (cm) |
| --- | --- | --- | --- | --- | --- |
| E0 | 79.22<br>(78.53–79.90) | 61.49<br>(60.60–62.37) | 81.14<br>(79.09–83.17) | 0.496<br>(0.296–0.830) | 5.300<br>(1.347–9.015) |
| E1 | 92.44<br>(91.71–93.16) | 90.04<br>(89.13–90.95) | 82.38<br>(80.17–84.46) | 0.114<br>(0.054–0.186) | 1.159<br>(0.699–1.573) |
| A1 | 84.65<br>(84.01–85.27) | 77.32<br>(76.49–78.19) | 66.74<br>(64.40–69.08) | 2.445<br>(2.250–2.640) | 4.915<br>(4.577–5.247) |
| A2 | 78.67<br>(78.04–79.29) | 90.02<br>(89.11–90.94) | 48.93<br>(47.31–50.58) | 0.114<br>(0.054–0.186) | 1.159<br>(0.699–1.573) |

Values are point estimates (95% patient-level percentile bootstrap confidence intervals; 10,000 resamples). Accuracy, Macro F1, and Group F1 are expressed as percentages. Macro F1 refers to the GT-present single-value-field macro average. Group F1 is the equal mean of the three patient-level set-F1 group means; valid empty–empty sets contribute 1. MAE and RMSE pool valid point-valued pairs from tumor size and proximal/distal margins. Each configuration used the same 500 patients and 39 target fields; numerical-error denominators depend on valid numeric pairs. E0, reduced prompting; E1, engineered prompting with both components; A1, deterministic Micro-first processing disabled; A2, Group runner removed.

This table provides the complete numerical-error results, including RMSE, alongside the principal metrics reported in main Table 5.

Reference correction did not improve every metric: E1/A2 MAE decreased from 0.119 to 0.114 cm, while RMSE increased from 1.097 to 1.159 cm. No model predictions were changed.

**Supplementary Table S6. Paired comparisons of EXAONE E1 with the other configurations after reference correction in the 500-patient test cohort.**

| Comparison | Metric | Difference (95% CI) | P value | Holm-adjusted P |
| --- | --- | --- | --- | --- |
| E1 − E0 | Accuracy | 13.226 (12.790 to 13.662) | 0.0001 | 0.0015 |
| E1 − E0 | Macro F1 | 28.555 (27.777 to 29.341) | 0.0001 | 0.0015 |
| E1 − E0 | Group F1 | 1.241 (-0.184 to 2.687) | 0.0926 | 0.3704 |
| E1 − E0 | MAE | -0.382 (-0.713 to -0.187) | 0.0160 | 0.0960 |
| E1 − E0 | RMSE | -4.141 (-8.095 to -0.074) | 0.0324 | 0.1620 |
| E1 − A1 | Accuracy | 7.795 (7.369 to 8.236) | 0.0001 | 0.0015 |
| E1 − A1 | Macro F1 | 12.716 (12.084 to 13.351) | 0.0001 | 0.0015 |
| E1 − A1 | Group F1 | 15.638 (13.944 to 17.385) | 0.0001 | 0.0015 |
| E1 − A1 | MAE | -2.332 (-2.522 to -2.139) | 0.0001 | 0.0015 |
| E1 − A1 | RMSE | -3.756 (-4.275 to -3.305) | 0.0001 | 0.0015 |
| E1 − A2 | Accuracy | 13.769 (13.108 to 14.421) | 0.0001 | 0.0015 |
| E1 − A2 | Macro F1 | 0.017 (-0.033 to 0.068) | 0.5162 | 1.0000 |
| E1 − A2 | Group F1 | 33.455 (30.747 to 36.096) | 0.0001 | 0.0015 |
| E1 − A2 | MAE | 0.000 (0.000 to 0.000) | 1.0000 | 1.0000 |
| E1 − A2 | RMSE | 0.000 (0.000 to 0.000) | 1.0000 | 1.0000 |

Differences are E1 minus the comparison setting, in percentage points for Accuracy and F1 and in centimeters for MAE/RMSE. Positive Accuracy/F1 differences and negative numerical-error differences favor E1. Confidence intervals are pointwise 95% percentile intervals. P values are approximate two-sided centered paired-bootstrap values; Holm correction covers all 15 comparisons in this table. Pointwise intervals are not simultaneous intervals or inversions of the Holm-adjusted test. E1 and A2 had zero MAE/RMSE differences in the observed and bootstrap statistics; this does not establish identity of every prediction or equivalence for other metrics.

**Supplementary Table S7. Recorded token usage and cumulative LLM-call time per patient in the 500-patient internal test cohort.**

| Model | Setting | Input tokens | Output tokens | Total tokens | LLM-call time (s) |
|---|---|---|---|---|---|
| EXAONE | E0 | 67,656.6 ± 12,201.0 | 17,010.3 ± 2,962.1 | 84,666.9 ± 14,601.0 | 267.31 ± 48.61 |
| EXAONE | E1 | 94,969.3 ± 21,011.6 | 17,212.4 ± 3,190.3 | 112,181.7 ± 23,031.0 | 294.58 ± 56.83 |
| EXAONE | A1 | 104,891.5 ± 18,487.0 | 17,286.3 ± 2,665.9 | 122,177.8 ± 20,242.0 | 313.45 ± 49.67 |
| EXAONE | A2 | 243,754.5 ± 41,210.3 | 28,490.6 ± 3,932.2 | 272,245.1 ± 43,807.6 | 511.60 ± 72.99 |

Values are mean ± sample standard deviation (SD) per patient across the same 500 patients, with one episode and 39 target fields per patient. SD describes between-patient variation and is not a 95% confidence interval. All four EXAONE configurations used the institution-local RTX 5090 environment. Token totals count each saved group-level usage record once, recovering losses from integer allocation to member fields. These resource measurements are independent of reference correction.

Time is the sum of recorded LLM-call durations for each patient. It includes HTTP request/response and service waiting time, and call-wrapper overhead for final aggregation. Recorded successful retries are included. Document construction, other work outside the timers, model startup, downtime, and unrecorded failed or interrupted calls are excluded; the values are not end-to-end workflow times or GPU-only compute times.

Equivalent mean ± SD times in minutes per patient were E0, 4.46 ± 0.81; E1, 4.91 ± 0.95; A1, 5.22 ± 0.83; and A2, 8.53 ± 1.22. E0, reduced prompting; E1, engineered prompting with both components; A1, deterministic Micro-first processing disabled; A2, Group runner removed.

### Supplementary Figure S1

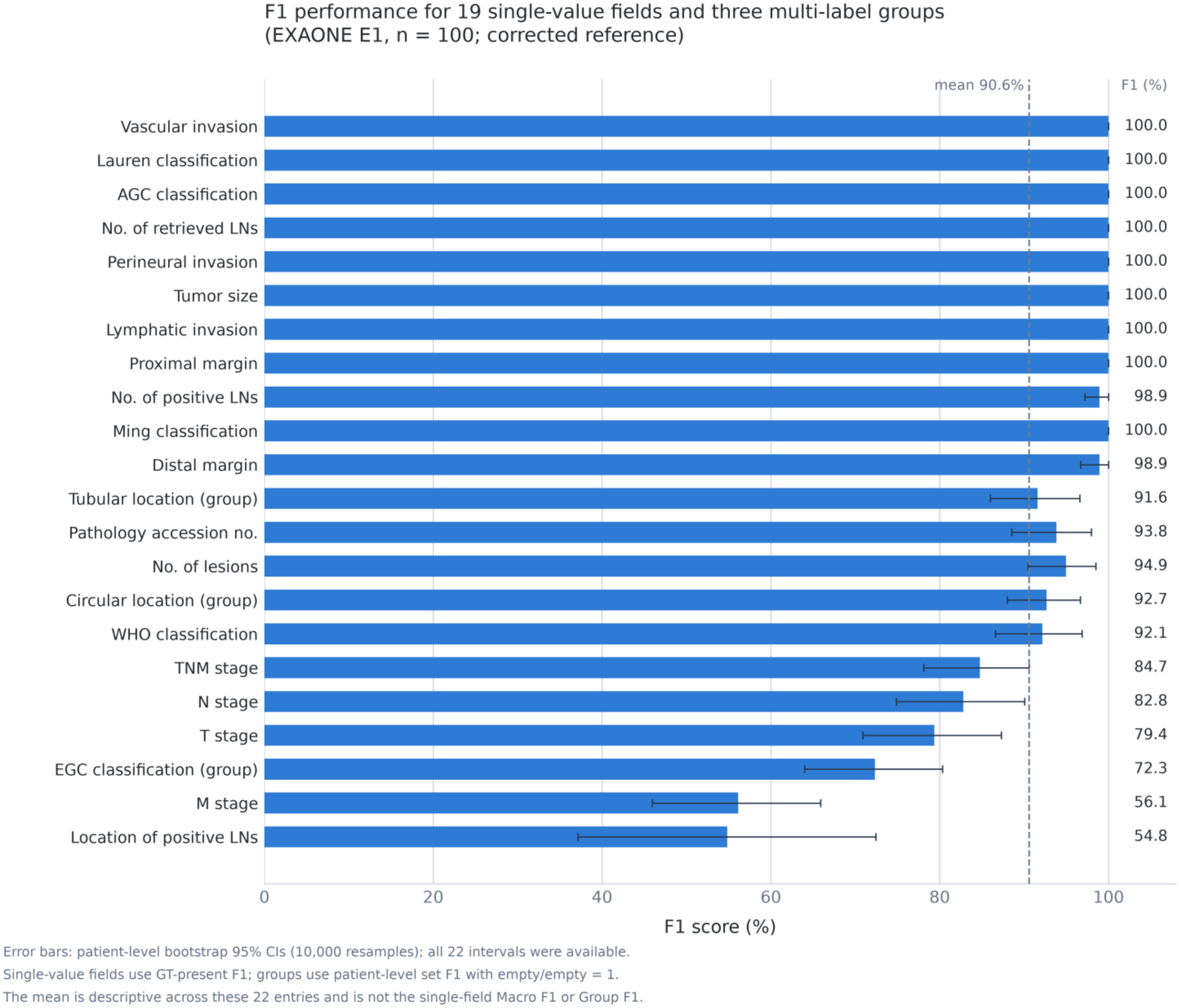


Field-level F1 performance of EXAONE E1 after reference correction in the 100-patient development cohort. Nineteen single-value fields use GT-present F1; circular location, EGC classification, and tubular location use patient-level set F1 with valid empty/empty sets assigned 1. Error bars are pointwise patient-bootstrap 95% percentile confidence intervals from 10,000 resamples (seed 42). The dashed line marks the unweighted descriptive mean across the 22 entries (90.6%), not the 19-field Macro F1 or three-group Group F1. Field-specific F1 denominators can differ. Degenerate intervals at 100% describe the empirical resampling distribution, not perfect population performance.

### Supplementary Figure S2

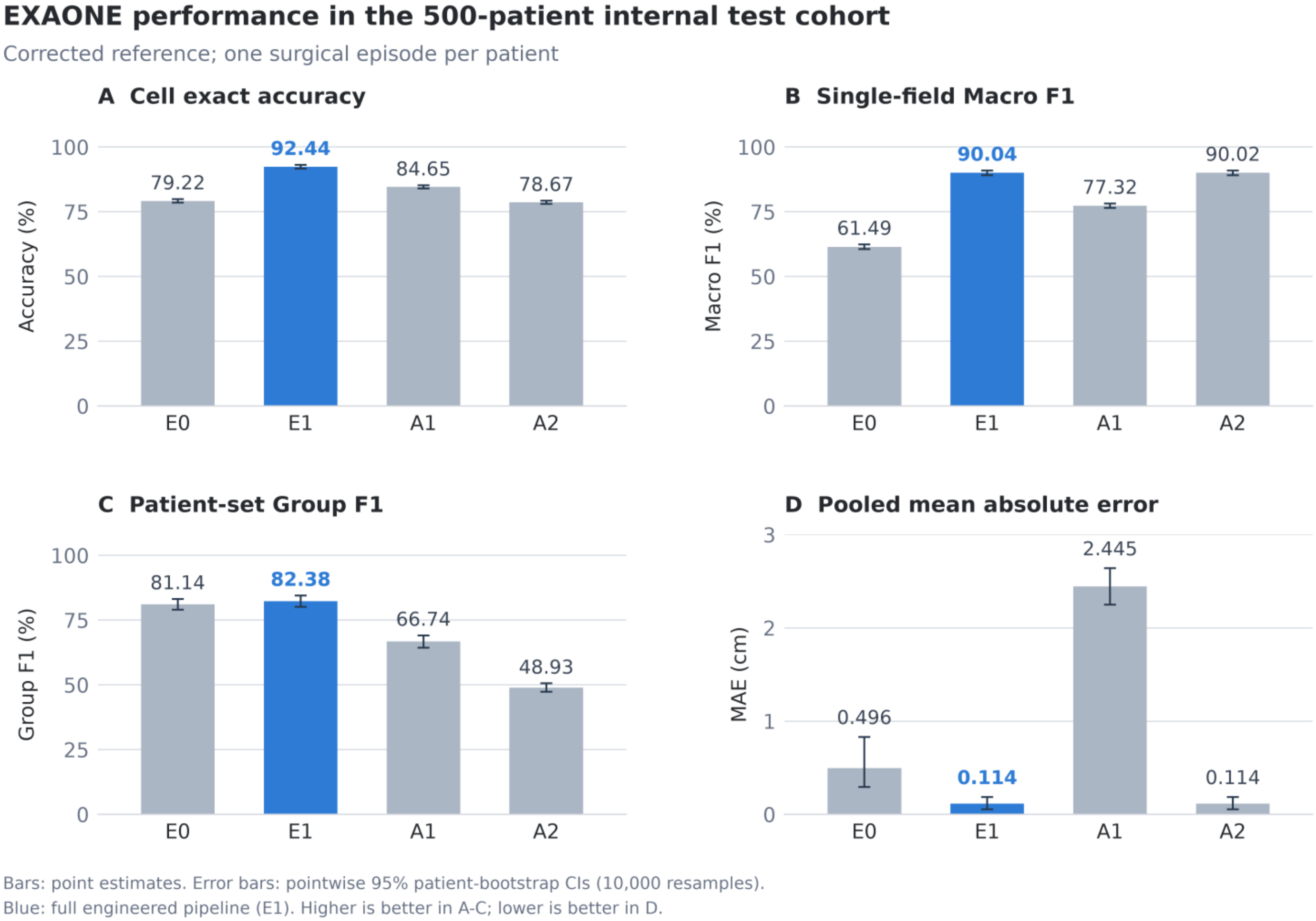


Performance of EXAONE after reference correction in the 500-patient internal test cohort. Panels show cell exact accuracy (A), single-field Macro F1 (B), patient-set Group F1 (C), and pooled MAE (D). Each setting used the same 500 patients, one surgical episode per patient, and 39 target fields. Error bars are pointwise patient-bootstrap 95% percentile confidence intervals from 10,000 resamples (seed 42). Macro F1 averages 19 reference-present single-value field scores. Group F1 equally averages three group-specific patient-set F1 means; valid empty/empty sets receive 1. MAE pools valid point-valued pairs for tumor size and proximal/distal margins; its denominator can differ across settings. E0, reduced prompting; E1, full engineered pipeline; A1, deterministic Micro-first processing disabled; A2, Group runner removed. Paired comparisons are reported separately in Supplementary Table S6; CI overlap alone is not a paired significance test.

### Supplementary Appendix A

#### AI/LLM Implementation and Reproducibility Details

This appendix describes the extraction implementation and finalized evaluation of 39 pathologic Cancer Registry fields in the 100-patient development cohort and the patient-disjoint 500-patient internal test cohort. Inference details were reconstructed from the archived registry_pipeline source, the main notebook, and the experimental record. The evaluation sections describe the subsequent harmonized reanalysis of saved predictions against original and corrected registry references; this reanalysis did not rerun model inference. Historical settings that were not preserved are distinguished from the recorded internal-test environment and final statistical analysis. The field definitions are provided in Supplementary Table S4.

#### A1. Model specifications

Three open-weight models were compared in the development cohort. The model identifier was passed to an OpenAI-compatible chat-completions endpoint through LLM_MODEL. The EXAONE artifact below is the repository-style identifier stored as the code default; MedGemma and Qwen3 identifiers are those recorded in the experimental settings. The separate 500-patient test evaluated EXAONE only, using E0, E1, A1, and A2.

**Table A1. Model artifacts and hardware recorded for the development and internal-test experiments.**

| Model | Recorded artifact identifier | Precision / quantization | GPU | Revision status |
| --- | --- | --- | --- | --- |
| EXAONE | LGAI-EXAONE/EXAONE-4.0-32B-AWQ | AWQ; 32B | NVIDIA H100 (development); single NVIDIA RTX 5090, 32 GB (internal test) | Historical repository revision and calibration details not archived; the later test setup does not establish the historical revision |
| MedGemma | MedGemma-27B-Text-FP8-Dynamic | Dynamic FP8; 27B text | NVIDIA RTX 3090 | Experimental name recorded; exact hub/local path and revision not archived |
| Qwen3 | Qwen3-32B-FP8-Dynamic | Dynamic FP8; 32B | NVIDIA RTX 3090 | Experimental name recorded; exact hub/local path and revision not archived |

The development experiments used EXAONE on an H100 GPU and MedGemma/Qwen3 on an RTX 3090 GPU. Cross-model accuracy comparisons are potentially confounded by quantization and inference settings, and latency comparisons are additionally hardware-confounded. Historical model repository commits, tokenizer revisions, context-length overrides, AWQ calibration details, and FP8 build provenance were not preserved in the archived snapshot. The 500-patient EXAONE test used a different environment (single RTX 5090, 32 GB; vLLM 0.14.0); it is not an exact reconstruction of the historical development environment.

#### A2. Inference environment

The Python client sent HTTP POST requests to /v1/chat/completions using an OpenAI-compatible request schema. The archived EXAONE endpoint hostname was exaone-vllm, and the client normalized the standard prompt_tokens, completion_tokens, and total_tokens response fields. The HTTP timeout was 600 seconds per request. For the 500-patient internal test, inference was performed on an institution-local GPU server. Original patient identifiers and surgery dates were retained for episode linkage and local result review. Ethics details are addressed in the main manuscript.

**Table A2. Runtime information available for the archived development implementation and the internal test.**

| Component | Recorded value | Status |
| --- | --- | --- |
| Application Python | 3.10.20 | Recorded in the main notebook metadata |
| Client interface | OpenAI-compatible /v1/chat/completions over HTTP | Verified in llm/client.py |
| Model server | Historical OpenAI-compatible/vLLM-style endpoint; internal test vLLM 0.14.0 | Historical server version unavailable in the archived snapshot; internal-test version recorded |
| GPU mapping | Development: H100 for EXAONE; RTX 3090 for MedGemma/Qwen3. Internal test: one RTX 5090, 32 GB, for EXAONE | Recorded in the manuscript |
| Core Python packages | pandas, NumPy, requests; optional bert-score utilities | Imports verified in historical source; historical package versions were not pinned in that snapshot |
| CUDA stack | CUDA, NVIDIA driver, cuDNN, PyTorch, Transformers versions | Historical complete stack unavailable in the reviewed snapshot; not inferred from the current machine |

The client was model-server agnostic beyond the OpenAI-compatible API contract. The historical inference snapshot did not preserve a complete dependency lockfile, container manifest, model-server command line, or operating-system image identifier. The internal test separately recorded EXAONE inference on one 32-GB RTX 5090 GPU with vLLM 0.14.0. Current evaluation code and analysis settings describe the finalized reanalysis and do not establish historical inference-environment identity.

#### A3. Generation settings and execution limits

**Table A3. Decoding parameters transmitted by the application.**

| LLM stage | Temp. | Top-p | Maximum output tokens | System message |
| --- | --- | --- | --- | --- |
| Single-field evidence extraction | 0.0 | 1.0 | Omitted; server default | None |
| Single-field final aggregation | 0.0 | 1.0 | Omitted; server default | None |
| Group evidence extraction | 0.0 | 1.0 | 1,024 | Careful clinical extractor; JSON only |

The request payload did not specify top-k sampling, stop sequences, repetition/frequency/presence penalties, beam search, best-of, an inference seed, or a reasoning-mode flag. Those behaviors therefore followed the deployed model-server defaults. Temperature 0.0 reduces sampling variability but does not establish bitwise determinism across server versions, kernels, or hardware.

Documents were split into 4,000-character windows with 200-character overlap and a maximum of six chunks. Single-field evidence collection stopped at 12 calls or 12,000 accumulated tokens per field. Numeric fields stopped at the first valid hit and at four evidence calls; nonnumeric fields generally stopped after two valid hits. Final aggregation followed evidence collection and was not gated by that token threshold. The serialized evidence object was truncated at 60,000 characters. Group calls submitted only the first 4,000-character chunk of a selected section.

#### A4. Prompting strategy

Single-value fields used two LLM stages: evidence extraction followed by final aggregation and deterministic post-validation. Multi-label fields were handled by the Group runner described in A6. E0 and E1 differed primarily in the per-chunk evidence prompt; downstream aggregation, parsing, and code-based validation remained active in both configurations. Accordingly, E0 is most precisely described as a reduced evidence-prompt baseline within the same structured pipeline.

**Table A4. Operational difference between the reduced (E0) and engineered (E1) prompts.**

| Prompt element | E0 reduced prompt | E1 engineered prompt |
| --- | --- | --- |
| Input fields | Column, type, source tag, document excerpt | Same fields plus serialized DATA-SPEC definition/method/format |
| Output contract | JSON-only; meta, mentions, normalizations, candidates, found | Same structured JSON contract |
| Grounding rules | No explicit rule block | Source-only evidence, evidence/value consistency, negation handling, abstention |
| Section rules | No explicit prompt rule | MICRO priority; GROSS fallback and NO RESIDUAL/PRIOR SOURCE exceptions |
| Choice fields | Schema only | Allowed-label mapping, prohibited-condition checks, conditional extraction |
| Final aggregation | Full evidence aggregation and post-validation retained | Full evidence aggregation and post-validation retained |
| Group fields | Options, task instruction, JSON schema, and system message retained | Same plus common and choice-specific grounding rules |

The runtime prompt skeleton was:

```
JSON output only
[COLUMN] {column_name}
[TYPE] {str | int | float | group}
[SOURCE] {source_tag}
[DATA-SPEC] {field definition and method}       # E1 only
[DOCUMENT EXCERPT] {document_chunk}
[GROUNDING / CHOICE RULES] {...}               # E1 only
[OUTPUT SCHEMA] {meta, mentions[], normalizations[], candidates[], found}
```

The engineered rules required verbatim source evidence, disallowed use of the DATA-SPEC text as evidence, marked negation explicitly, prohibited unsupported opposite-concept inference, and instructed the model to abstain when evidence was insufficient. Candidate values and their evidence had to originate from the same mention. In NO RESIDUAL cases, a prior pathology source was prioritized when present; a field-specific instruction could instead require the current report's gross specimen description.

### A5. Micro-first implementation

#### A5.1 Section detection

Rendered source documents were separated at SOURCE and PRIOR SOURCE markers. A microscopic subsection was detected case-insensitively from a header matching <Micro ...> and ended at the next angle-bracketed section header. The header was retained with the extracted text to preserve provenance. A microscopic body shorter than 20 characters was treated as absent.

#### A5.2 Single-value pathway

For integer and continuous fields, when MICRO_FIRST was enabled and the field method did not explicitly designate GROSS as primary, valid microscopic sections were placed first and followed by at most the first two remaining sections. This deterministic reordering was not applied to string fields; string fields relied on the engineered prompt's section-priority instruction and final aggregation. Fields whose method contained GROSS without a microscopic instruction bypassed Micro-first reordering.

```
if MICRO_FIRST and field_type in {int, float} and not gross_primary:
    sections = valid_micro_sections + first_two(remaining_sections)
for section and chunk until the call/token/early-stop limit:
    evidence_objects.append(extract_evidence(chunk))
final = aggregate(evidence_objects, data_spec)
final = post_validate(final, evidence_objects, data_spec)
```

#### A5.3 Exceptions and conflict handling

PRIOR SOURCE sections were processed even after an otherwise sufficient current-source hit, which prevented a current pTx/pNx/pMx placeholder from suppressing an earlier diagnostic specimen. The final aggregation prompt applied the following priority: PRIOR SOURCE evidence; agreement with the DATA-SPEC method and designated section; MICRO over GROSS; record date closest to surgery when other conditions were equal; and presence of source evidence. Candidate/value pairs without evidence, negated candidates, unsupported coded labels, and selected field-specific contradictions were removed during post-validation.

The Group runner obeyed the same global MICRO_FIRST flag. It excluded PRIOR SOURCE unless the field method mentioned NO RESIDUAL or prior pathology. For non-GROSS-primary groups, enabled MICRO_FIRST prioritized MICRO sections, submitted MICRO-only text, and allowed the documented full-section fallback only after no MICRO candidate. In A1 these steps and the fallback were bypassed; source order and unsliced text were retained, and the MICRO/GROSS base evidence weight was fixed at 1.0.

**A1 ablation implementation detail**

MICRO_FIRST also gated the Group runner's section prioritization, MICRO-only slicing/fallback, and MICRO/GROSS base weighting. A1 disabled these deterministic code-level transformations while retaining joint group routing and multi-hot expansion; it therefore isolated the contribution of deterministic code-level Micro-first processing without removing the Group runner.

#### A6. Group runner implementation

Column names matching a registered base name plus numeric suffix were routed jointly by group. The three study groups were all multi-hot; the runner also contained generic one-hot support, but no active study group used it.

**Table A5. Multi-label groups included in the 39-field evaluation.**

| Group | Member labels | Number of output columns |
| --- | --- | --- |
| EGC classification | I, IIa, IIb, IIc, III, Unknown (99) | 6 |
| Circular location | Lesser curvature, greater curvature, anterior wall, posterior wall, circular, unknown | 6 |
| Tubular location | Upper, middle, lower, duodenum, esophagus, jejunum, remnant stomach, small intestine | 8 |

Before prompting, the runner loaded the episode manifest. If loading failed or no matching C_ pathology report existed, it made no LLM call and expanded an empty selection (zero usage) to 0 for every group member.

Each group prompt listed all allowed indices and requested every supported option. Returned JSON included mentions, normalized indices and labels, evidence spans, assertion/negation state, and provenance. The verifier rejected empty, negated, denied, or generic EGC evidence. Circular- and tubular-location evidence required token containment in the submitted section; after that check, an alias mismatch could pass. EGC types required an explicit alias. Compound evidence was scanned for additional member aliases, enabling multi-index recovery.

Candidates were deduplicated per index by source, section, and evidence. Each registered group used min_hits=1; the generic strength >=1.5 fallback remained available for specifications requiring more hits. Only EGC applied unknown exclusivity, dropping 99 when a specific subtype co-occurred. Selected indices expanded to 20 binary member columns. A2 bypassed group routing and processed them independently.

The runner submitted only the first 4,000-character chunk of each selected section and stopped after the first verified group hit. This early-stop behavior is part of the evaluated implementation and should be preserved in a reproduction.

MICRO_FIRST gated three Group-runner effects: section prioritization, MICRO slicing/fallback, and MICRO/GROSS evidence weighting. A1 disabled all three and fixed the base weight at 1.0 while retaining original source order and unsliced text, joint multi-label routing, validation, deduplication, early stopping, and 20-column expansion.

Usage was stored once per group. Expanded rows divided latency equally and token counts by integer floor, so summing expanded token rows could lose rounding remainders. For the 500-patient resource analysis, exact saved group-level token totals were counted once and combined with usage from the 19 single-value fields; A2 instead summed usage from all 39 independently processed fields. Group timing allocations summed to one group-level duration. All 500 patients were included in each configuration's patient-level mean and sample SD, including patients with explicitly recorded zero usage.

Recorded cumulative LLM-call time includes saved successful extraction retries and final aggregation. Most timers surround the HTTP request/response; final aggregation also includes call-wrapper overhead. The sums therefore include network/service waiting and some client processing, but exclude document generation, model startup, other processing outside the timers, downtime, and unrecorded failed or interrupted calls. These measurements are neither end-to-end workflow time nor GPU-only compute time. Supplementary Table S7 reports the 500-patient resource distributions as mean ± sample SD, independently of reference correction; the SDs are not confidence intervals.

#### A7. Output representation and finalized evaluation

##### A7.1 Output representation

Each LLM response was canonicalized to a structured object containing meta, mentions, normalizations, candidates, found, and a final decision. Nested and top-level final fields were synchronized for backward compatibility. Raw request/response payloads, token usage, latency, patient/episode key, field or group name, stage, and timestamp were written to the debug output. Supported values were written to the prediction CSV; an unresolved single value was stored as NA, while an unselected group member was stored as 0.

##### A7.2 Upstream and evaluation-time normalization

Common null-like tokens (empty string, null, none, nan, na, and n/a; case-insensitive) were normalized internally. Enumerated labels were mapped to registry codes parsed from the DATA-SPEC. For numeric fields, values such as integer-formatted floats and comma-separated numerals were standardized. An 'X out of Y' expression was resolved to X or Y according to the field-specific example in the specification; when no example was available, Y was used. A non-enumerated numeric string was reduced to its first numeric token; a failed enumerated mapping was set to NA instead of extracting an arbitrary digit.

At evaluation, numeric representations were standardized using exact decimal values, including equivalence of integer and decimal spellings such as 1 and 1.0. No clinical tolerance was applied to point-valued exact matches. Category values were checked against field-specific allowed codes. Researcher-confirmed T-stage code 98 was accepted without assigning an undocumented clinical label. Supplementary Table S4 distinguishes this final-evaluation extension from the codes in the original extraction specification. A proximal-margin relation such as $<0.5$ retained its operator and threshold: it could match the same normalized relation for extraction scoring but was not imputed to a point for MAE/RMSE.

In the archived inference implementation, pathology accession predictions were canonicalized to an uppercase S followed by nine digits. A shorthand such as S10-20 retained the left digit string and zero-padded the right part to nine digits in total; other strings were reduced to digits and padded or truncated as implemented upstream. These historical output transformations are distinct from evaluation-time normalization. The finalized evaluator used the saved predictions, removed whitespace symmetrically from reference and predicted accession strings, and preserved all remaining characters, prefixes, and digits. It did not uppercase, pad, truncate, remove punctuation, or fuzzy-match identifiers to manufacture agreement. Non-identifier text retained its spelling after outer whitespace and null-token handling.

##### A7.3 Unified field-specific metrics

**Table A6. Final evaluation definitions applied to both cohorts and both reference versions.**

| Metric | Final implementation used in the manuscript |
| --- | --- |
| Cell-level accuracy | Exact normalized matches divided by reference-scorable patient–field cells, including confirmed absence matches. The fixed cohorts target 3,900 cells (100 × 39) and 19,500 cells (500 × 39). Required known values omitted by the model are incorrect; missingness is not globally equated with zero. |

| Metric | Final implementation used in the manuscript |
| --- | --- |
| Single-field F1 / Macro F1 | For each of the 19 single-value fields, use reference-present observations, including numeric zero. A correct extraction is TP; a valid incorrect nonempty prediction contributes FP and FN; a missing, invalid, or failed prediction contributes FN. $F1 = 2TP/(2TP + FP + FN)$. Macro F1 is the unweighted mean of defined field F1 values, not an average across category labels. Reference absence is excluded from this F1 but remains in accuracy. |
| Group F1 | For each patient and group, use sets of positive labels and $F1 = 2TP/(2TP + FP + FN)$. Valid empty–empty sets score 1; one-sided empty sets score 0. Invalid or failed prediction groups score 0 and remain in the denominator. Average within each of the three groups, then weight the group means equally (one third each). GT-empty groups are included; unresolved GT is not an empty-set success. |
| Pooled MAE / RMSE | Pool valid point-valued reference–prediction pairs across tumor size and proximal/distal margins. $MAE = \text{mean}(\lvert \text{prediction} - \text{reference} \rvert)$; $RMSE = \text{sqrt}(\text{mean}((\text{prediction} - \text{reference})^2))$, in cm. Do not average the three field-level errors. Missing, invalid, failed, or bounded numeric values are excluded from point-error calculations. Report numeric-pair coverage alongside conditional errors where available. |
| Numeric-pair coverage | Number of scorable numeric pairs divided by the number of valid point-valued numeric reference cells. This can differ between configurations; a small conditional MAE does not establish correct extraction for omitted values. |
| Resource use | Original development-run resource summaries were retained. Internal-test input/output/total tokens and recorded cumulative LLM-call time were aggregated per patient from saved usage records for all 500 patients in each setting. Exact group tokens were counted once, restoring allocation remainders. Results are mean ± sample SD (Supplementary Table S7); resource values are independent of GT correction. |

The 19 single-value fields include the three continuous measurements, which contribute exact-extraction F1 in Supplementary Figure S1 and Supplementary Table S1 as well as point-valued errors where eligible. Macro F1 averages defined field F1 values; undefined field statistics are disclosed rather than assigned a perfect score. The 20 binary members are evaluated jointly as three patient-level sets for the primary Group F1. The descriptive mean of 19 single-field and three group F1 values in the field-level supplement is a separate 22-entry summary, not the primary Macro F1 or Group F1 endpoint.

Blank and zero rules were field-specific and shared across cohorts and configurations. The 20 binary group-member columns treated blank as unselected (0) in both reference and prediction. Single-value blanks were never universally converted to zero. The specification permitted absence for lesion count under its unspecified-count condition, AGC under its non-AGC or unspecified-Borrmann condition, and N/TNM stage when the specified explicit stage was absent. A genuine AGC code 0 or N-stage code 0 remained a known value, distinct from absence. Legacy M-stage reference blanks were interpreted as zero under the researcher-confirmed convention; an empty M-stage prediction against this known zero remained incorrect.

For the other reviewed single-value reference blanks, confirmed absence was encoded separately from numeric zero. A valid empty prediction matched confirmed absence, including a normally required field, whereas a nonempty prediction against that confirmed absence was incorrect. An absent location of positive lymph nodes was supported by a zero positive-node count or an explicit reviewed absence state; unavailable location information did not imply zero positive nodes. Invalid or technically failed predictions were not treated as valid absence. Unresolved reference states were not automatically converted to absence or selected according to the model prediction.

Main Tables 3 and 4 report corrected-reference development performance. Supplementary Table S3 provides the full development-cohort estimates before and after reference correction for all eight settings, with 95% confidence intervals and descriptive changes. Supplementary Table S1 and Figure S1 use the corrected EXAONE E1 reference. After correction, development E1 accuracy was 93.10%, Macro F1

91.40%, and Group F1 85.53%. In the independent-patient internal test, corresponding E1 values were 92.44%, 90.04%, and 82.38% (main Table 5; Supplementary Figure S2). The main performance tables display MAE as the continuous-error summary; RMSE is retained in Supplementary Table S3 for development and Supplementary Table S5 for the internal test. The complete paired test-cohort contrasts, including RMSE, are reported in Supplementary Table S6. The development-cohort before–after changes are descriptive and do not constitute an additional independent test. The development audit confirmed 29 registry errors among 565 source-reviewed historical EXAONE E1 discrepancies (5.13%; 29/3,900 = 0.74%). This denominator precedes the finalized evaluator.

#### A8. Reproducibility statement

##### A8.1 Cohort sampling and experimental modes

The development cohort contained 100 selected patients from the previously described 5,884-patient cohort, with random_state=42 for sampling. For the internal test, all development patient identifiers were excluded before randomly selecting 500 unique patients from eligible 2016–2023 episodes (seed 42). One episode per selected patient was fixed using an episode-selection seed of 42 when multiple episodes were eligible. The same 500 patient–episodes and source-document bundles were used for E0, E1, A1, and A2. Episode matching used patient identifier and surgery date. Sampling seeds are distinct from an LLM inference seed, which was not explicitly supplied in the archived request payload.

**Table A7. Experimental configurations.**

| Setting | Evidence prompt | Single-value Micro-first | Group routing |
| --- | --- | --- | --- |
| E0 | Reduced | On | On |
| E1 | Engineered | On | On |
| A1 | Engineered | Off for numeric single-value section reordering | On; joint routing retained, with Group runner Micro-first prioritization and slicing off and section-type weighting neutralized |
| A2 | Engineered | On | Off; member columns processed independently |

For the internal test, E1 generated the shared document bundle and subsequent configurations reused it, holding document retrieval and rendering constant while prompt or routing components changed. Environment variables controlled the experimental mode, output directory, endpoint, model identifier, document directory, and ablation flags. Final evaluation aligned fixed predictions to one episode per patient within each cohort. The 100-patient reanalysis covered eight settings (E0/E1 for three models and EXAONE A1/A2); the 500-patient analysis covered four EXAONE settings. Original and corrected references were evaluated separately under the same field rules without changing predictions or pooling cohorts.

##### A8.2 Confidence intervals, paired comparisons, and traceability

Pointwise 95% percentile confidence intervals for accuracy, Macro F1, Group F1, pooled MAE, and pooled RMSE were calculated using 10,000 patient-level bootstrap resamples with replacement (seed 42). All 39 fields within a patient's single evaluated episode were kept together. The portable development adapter explicitly set 10,000 resamples; the test paired-bootstrap program used the same resample count and seed. These final analysis settings supersede the earlier evaluator default of 2,000 resamples. Percentile limits were the 2.5th and 97.5th percentiles. A confidence interval was reported only when the point estimate and all resampled statistics were finite; undefined and degenerate distributions were flagged. A [0, 0] error interval reflects a degenerate empirical bootstrap distribution, not proof of zero population error.

For the 500-patient cohort, each resample used the same patient multiplicities for E1, E0, A1, and A2. Contrasts were E1 minus each comparator for five evaluated metrics: accuracy, Macro F1, Group F1, pooled MAE, and pooled RMSE. Approximate two-sided centered-bootstrap p values were computed as (1 + the number of draws with |delta_b − delta_observed| >= |delta_observed|)/(B + 1), with a numerical round-off tolerance only. Holm adjustment covered the fixed family of 15 comparisons, including the RMSE contrasts retained in Supplementary Table S6; displaying MAE without RMSE in the main tables did not change that family or the adjusted p values. Pointwise percentile intervals are not simultaneous intervals and are not inversions of the Holm-adjusted tests. A constant zero contrast received $p = 1$; nonzero degenerate contrasts did not receive a manufactured minimum p value. Development-cohort and reference before–after changes were reported descriptively; no p values or change intervals were inferred by subtracting separate confidence limits.

The harmonized scoring rules and statistical procedures were finalized after inspection of point estimates. Bootstrap uncertainty is conditional on fixed predictions, reference annotations, and the scoring policy; it does not include adjudication uncertainty or variation across repeated generations. Evaluation and bootstrap programs record source and policy hashes, cohort alignment, and aggregate diagnostics. Historical request/response logs contained identifiers and source text as well as usage information and require controlled institutional storage; these records are not required in public reproducibility materials. No model decoding or prompt change was made by the final re-evaluation.

##### A8.3 Code traceability map

**Table A8. Inference and final-evaluation code map.**

| Function | Primary module(s) |
| --- | --- |
| Inference configuration, endpoint, ablations | core/config.py |
| Main routing and single-value extraction | core/pipeline.py |
| LLM request payload and usage logging | llm/client.py |
| Evidence/group prompt templates | llm/prompts.py; llm/extract.py |
| Section parsing and chunking | utils/text.py |
| Group definitions and execution | groups/specs.py; groups/utils.py; groups/runner.py |
| Historical inference normalization | utils/common.py; core/pipeline.py; eval/scoring.py |
| Final field rules and normalization | evaluation_v3_5/policy.py; evaluation_v3_5/engine.py |
| Final single-field, group, numeric metrics and percentile intervals | evaluation_v3_5/engine.py |
| Development-cohort portable re-evaluation | portable/run_evaluation.py (100 patients; 10,000 bootstrap resamples, seed 42) |
| Test-cohort paired-bootstrap statistics | scripts/paired_bootstrap_v1/run_bootstrap.py; bootstrap_core.py |
| Historical cohort sampling and launch | 02_MAIN_RUN_episode_key.ipynb |
| Frozen internal-test cohort and execution | scripts/freeze_test_cohort.py; scripts/run_frozen_experiment.py |
